# Associations between 20-year sleep duration trajectories from middle to early old age and risk of incident frailty

**DOI:** 10.64898/2026.12.08.26369920

**Authors:** Wenya Zhang, Benjamin Landré, Aline Dugravot, Archana Singh-Manoux, Séverine Sabia, Clémence Cavaillès

**Affiliations:** Université Paris Cité and Université Sorbonne Paris Nord, Inserm U1153, INRAE, Centre for Research in Epidemiology and Statistics (CRESS), Epidemiology of Ageing and Neurodegenerative diseases (EpiAgeing), Paris, France; Faculty of Brain Sciences, University College London, London, United Kingdom; Department of Psychiatry and Behavioral Sciences, University of California San Francisco, San Francisco, CA, USA

## Abstract

**Background** Sleep duration has been shown to be associated with frailty, but most previous studies have measured sleep at one time point. Whether long-term patterns of sleep duration are associated with subsequent frailty remains unclear. We examined the association between 20-year sleep duration trajectories and risk of incident frailty.

**Methods** We used data from the ongoing Whitehall II cohort study of 10,308 British civil servants recruited in 1985-88. Sleep duration trajectories were derived using group-based trajectory modeling based on self-reported nighttime sleep duration measured at four waves in 1985-88 (mean age=43.9 years), 1997-99 (55.0 years), 2002-04 (60.4 years), and 2007-09 (65.4 years). Incident frailty, based on Fried’s frailty phenotype, was measured using data at the three following waves (2012-13, 2015-16, and 2019-22).

**Findings** Among 5,418 participants (median [IQR] age=43.9 [39.1, 48.6] years, 1,471 (27.2%) female) with ≥2 sleep measures between 1985-88 and 2007-09 and free of frailty until 2007-09, five sleep duration trajectories were identified: persistent optimal (7h, 53.9%), persistent short (≤6h, 26.0%), persistent long (≥8h, 6.1%), transitioning from optimal to long (7.6%), and from short to optimal (6.4%). During a 10-year follow-up, 533 (9.8%) participants developed frailty. Compared with persistent optimal sleep duration, persistent short sleep was associated with a higher risk of frailty (HR=1.27, 95% CI 1.04-1.55) after adjustment for sociodemographic, behavioral, and health-related factors. When the frailty components were examined individually, persistent short sleep was associated with a higher risk of incident low grip strength (HR=1.18, 1.04-1.33) and slow walking speed (HR=1.32, 1.09-1.60).

**Interpretation** Persistent short sleep duration over twenty years was associated with a higher risk of incident frailty, suggesting that adequate sleep duration from middle to early old age may be a potential modifiable target for frailty prevention.

**Funding** The Whitehall II study has been supported by grants from the National Institute on Aging, NIH (R01AG056477, R01AG062553); UK Medical Research Council (R024227, S011676), and the Wellcome Trust (221854/Z/20/Z). SS and CC are funded by the European Union (ERC grant number 101043884). SS is also supported by the Fondation Alzheimer and the Fondation Vaincre Alzheimer, ASM and BL by France 2030 ANR-23-PAVH-0006.

**Research in context Evidence before this study:** We searched PubMed and Google Scholar from database inception to October 25, 2026, without language restrictions, to identify studies investigating the associations between sleep duration and frailty among middle-aged and older adults. Search terms included “sleep duration”, “sleep quantity”, “total sleep time”, “length of sleep”, “sleep duration trajectories”, “sleep pattern”, “sleep behavior”, “frailty”, “frailty syndrome”, and “frailty phenotype”. Previous studies have primarily examined cross-sectional associations, with both short and long sleep duration reported to be associated with a higher likelihood of frailty. Evidence from longitudinal associations between sleep duration patterns over time and frailty remain limited. In particular, the extent to which long-term sleep duration trajectories are associated with incident frailty and its components remains unknown.

*Added value of this study:* To our knowledge, this is the first cohort study to combine repeated assessments of sleep duration over two decades from middle to early old age with long-term follow-up for frailty incidence. Among 5,418 participants, we identified five distinct sleep duration trajectories. Persistent short sleep duration was associated with a higher risk of incident frailty over a 10-year follow-up. When studying the individual components of Fried’s frailty phenotype, persistent short sleep duration was associated with a higher risk of low grip strength and slow walking speed, but not with unintentional weight loss, low physical activity, and exhaustion.

*Implications of all the available evidence:* Our study extends prior evidence by showing that persistent short sleep duration from middle to early old age is associated with a higher risk of incident frailty, particularly in relation to motor and muscle function. These findings highlight the importance of monitoring sleep duration, starting as early as midlife, when investigating the relationship between sleep and healthy aging. Persistent short sleep duration could help identify individuals at higher risk of frailty. Intervention studies are needed to determine whether improving sleep duration can reduce frailty risk.

## Introduction

The aging of populations worldwide is accompanied by an increasing prevalence of age-related conditions that presents substantial challenges to healthcare systems.^1^ Frailty, characterized by a state of increased vulnerability to poor resolution of homeostasis following a stressor, resulting from the decline of physiological reserve across multiple organ systems,^2^ is common at older ages. It is associated with a range of adverse health outcomes, including falls, hospitalization, disability, reduced quality of life, and mortality;^3,4^ highlighting the importance of frailty for public health. There is some evidence suggesting that frailty onset and progression could be postponed or even reversed,^5^ underscoring the importance of identifying potential modifiable factors that could be targeted for early intervention and prevention strategies.

A range of health behaviors have been shown to be associated with risk of frailty^6^ but the role of sleep, a critical physiological process that plays an important role in physical and mental health,^7^ remains unclear. Studies have shown sleep duration to be associated with impaired physical functioning and increased risk of chronic diseases.^8,9^ Sleep patterns change at older ages, with sleep disturbances becoming more common.^10^ There is emerging evidence that suggests both short and long sleep duration to be associated with a higher likelihood of frailty.^11–13^ However, most studies are cross-sectional and sleep duration was assessed at a single time point, neglecting the dynamic aspect of sleep over time and providing limited insight into associations of persistent or changing sleep patterns across adulthood with subsequent frailty.

Some studies have investigated 7- to 12-year sleep duration trajectories in relation to risk of frailty.^14–16^ Persistent short sleep was consistently found associated with frailty,^14–16^ while this was not the case for persistent long sleep^14,16^ or changes from short or long sleep.^16^ These findings might partly reflect reverse causation, as the outcome was prevalent rather than incident frailty^14,15^ or the follow-up period was limited.^16^ Better understanding of how long-term trajectories of sleep duration from middle to early old age shape the risk of subsequent frailty is important for informing strategies aimed at promoting healthy aging.

Using data from the Whitehall II study, we 1) identified distinct 20-year trajectories of sleep duration; examined 2) their associations with the risk of incident frailty; and 3) whether these trajectories were differently associated with individual components of the frailty phenotype.

## Methods

### Study population

Participants were drawn from the Whitehall II study, an ongoing cohort study of 10,308 (6,895 men and 3,413 women) British civil servants aged 35 to 55 years at baseline in 1985-88.^17^ The baseline and consecutive waves of data collection conducted approximatively every 4 to 5 years consisted of questionnaires and a clinical examination. In addition, data over chronic conditions and mortality have been completed via linkage to electronic health records of the UK National Health Service. Written informed consent from participants and research ethics approval were renewed at each contact; the most recent approval was from the University College London Hospital Committee on the Ethics of Human Research (85/0938).

### Sleep duration

Sleep duration was assessed by questionnaire in 1985-88, 1997-99, 2002-04, and 2007-09 using the question “How many hours of sleep do you have on an average week night?”. Response options were: 5 hours or less, 6 hours, 7 hours, 8 hours, and 9 hours or more. For subsequent analyses, sleep duration was categorized as short (≤6 hours), optimal (7 hours), and long (≥8 hours).^18^ Participants with at least two out of four waves of data on sleep duration were included in analyses.

### Fried’s frailty phenotype

Frailty was measured in 2002-04, 2007-09, 2012-13, 2015-16, and 2019-22 using Fried’s frailty phenotype, composed of five criteria.^2^ Thresholds for each criterion were based on the original Fried’s frailty phenotype and are described in supplementary methods (appendix pp 2-3).^2^ The criteria included low grip strength, slow walking speed, weight loss, low physical activity, and exhaustion. Each criterion was treated as a binary variable, and summed up so that a score of 3 or more designated frailty. Incident frailty was defined as the first occurrence of frailty at the 2012-13, 2015-16, and 2019-22 examination among participants who were not frail at the 2002-04 and 2007-09 examinations (exposure period of sleep duration). Participants were censored at the midpoint between the last examination without frailty and the first examination at which frailty was identified for those who developed frailty over the follow-up, or at the date of attending the last clinical examination for others.

### Covariates

Covariates included socio-demographic, behavioral and health-related factors that were measured at the first available sleep duration measure (99.6% in 1985-88). In sensitivity analyses, measures of these covariates were used either at each of the sleep measure or at the last available measure of sleep duration.

Socio-demographic covariates included age, sex (men or women), ethnicity (White or non-White), educational level (low secondary school or less, secondary school, or higher than secondary school), occupational position (high [administrative], intermediate [professional or executive], or low [clerical or support]), and marital status (married/cohabiting or others).

Behavioral factors included smoking status (current, former, or never), alcohol consumption (never, 1-14 units per week, or >14 units per week) and body mass index (BMI, kg/m²). Health-related covariates included multimorbidity (number of prevalent chronic conditions according to electronic health records and study clinical visits, among diabetes, hypertension, coronary heart disease, stroke, cancer, depression, dementia, Parkinson’s disease, chronic obstructive pulmonary diseases, rheumatic arthritis, and osteoarthritis), and self-reported use of central nervous system (CNS) medications, that included anti-depressants, antipsychotics, hypnotics, anxiolytics, or Parkinson medications.

In sensitivity analyses, we also used self-reported physical activity (≥150 vs. <150 minutes/week of moderate to vigorous physical activities) and depressive symptoms (defined as scoring ≥4 on the General Health Questionnaire (GHQ)-Depression subscale) as covariates.^19^

## Statistical analysis

The baseline characteristics of participants were summarized as medians (interquartile ranges, IQRs) for continuous variables and frequencies (percentages) for categorical variables.

Differences by frailty status were tested using the Mann-Whitney U and the chi-square tests, respectively.

Group-based trajectory modeling (GBTM) was used to identify distinct sleep duration trajectories over 20 years.^20^ We tested models including 2 to 6 trajectory groups, with various combinations of linear and quadratic terms. The optimal model was selected based on the Bayesian Information Criterion (BIC) and Akaike Information Criterion (AIC) (lower absolute values correspond to better fit); the average posterior probability of group assignment (the likelihood that an individual belongs to a given trajectory; all trajectory groups should have a mean posterior probability ≥0.70, and each trajectory group should contain ≥5% of participants); and entropy (≥0.70); along with interpretability of trajectories (appendix pp 4-5).^21,22^

Associations between sleep duration trajectories and incident frailty were examined using multivariable Cox proportional hazard models with age as the timescale to yield hazard ratios (HRs) and their 95% confidence intervals (CIs). The proportional hazard assumption was checked using Schoenfeld test. Model 1 was adjusted for sociodemographic factors, Model 2 additionally included behavioral factors, and Model 3 further included health-related factors. In secondary analyses, the same approach was used to examine the associations between sleep duration trajectories and incidence of each individual criterion of Fried’s frailty phenotype.

We conducted several sensitivity analyses to assess the robustness of findings from the main analysis: (i) investigation of the associations of sleep duration changes between the first and last available sleep measure (nine groups; e.g., short to short, long to optimal, short to long) and incident frailty; (ii) interval-censored illness-death models to take into account the fact that the precise date at frailty onset was unknown (interval censored data) and that a person may have developed frailty and died between two waves of data collection making death a competing event; (iii) additional adjustment for depressive symptoms and physical activity; (iv) exclusion of participants using CNS medications at any sleep assessment; (v) test for potential effect modification by sex and depressive symptoms using interaction terms with sleep duration trajectory variable; and (vi) use of covariates from the last (instead of the first) wave of available sleep measure to assess the potential role of covariates on the pathway to frailty.

We also undertook two additional analyses to evaluate whether the findings on persistent short sleep duration could result from sleep duration at a specific wave or rather a dose-response between the number of times a person reported short sleep. First, we examined the association between sleep duration at each wave separately and incident frailty from wave 2012-13, among participants from the main analysis with sleep data at the respective wave. Second, we reported the hazard ratios (HRs) associated with the number of times (0, 1, 2, 3-4) a person reported short sleep between 1985-88 and 2007-09 among those with at least three sleep measures during this period.

All the statistical analyses were performed using R version 4.6.1 (R Project for Statistical Computing) and Stata version 16.1 (StataCorp), with a two-sided p value < 0.05 considered statistically significant.

## Results

### Characteristics of the population

From 10,308 participants recruited to the Whitehall II cohort study in 1985-88, the main analyses were based on 5,418 (1,471 women, 27.2%) participants who were free of frailty until 2007-09, had data on covariates and at least two sleep duration measures between 1985-88 and 2007-09 (appendix p 15). Over a mean [standard deviation, SD] follow-up of 10.0 [3.5] years, 533 (9.8%) participants developed frailty. Compared with non-frail participants, those with frailty during follow-up were older and more likely to be women, non-White, live alone, to have lower educational level, occupational position, not to consume alcohol, to have higher BMI, a greater number of comorbidities, to use CNS medications, to not follow weekly 150-min moderate-to-vigorous physical activity recommendation, and to have depressive symptoms at the first measure of sleep duration (table 1).

**Table 1.**
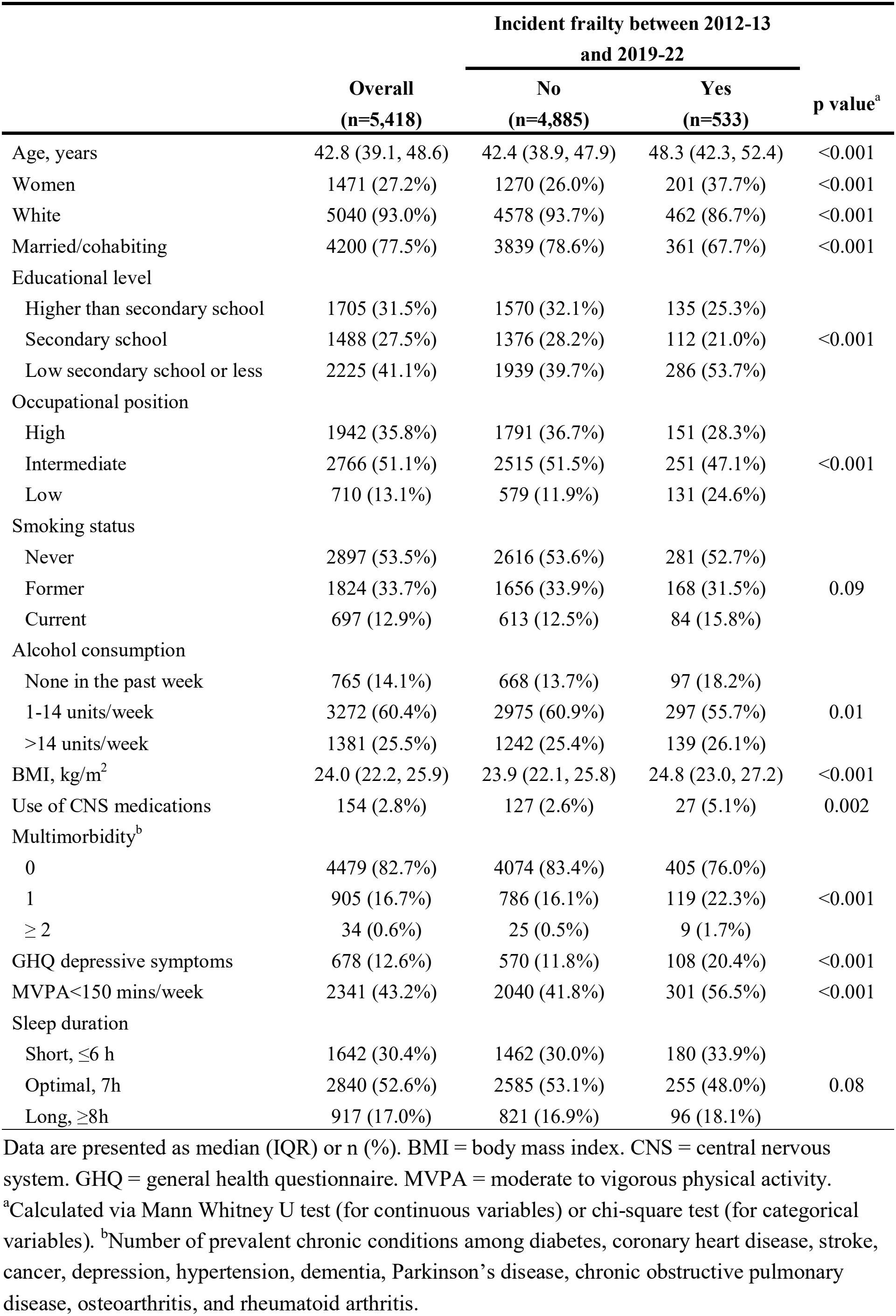
Characteristics of participants at baseline (1985-88) by frailty status (n=5,418).

|  |  | **Incident frailty between 2012-13 and 2019-22** |  |  |
|  | **Overall<br>(n=5,418)** | **No<br>(n=4,885)** | **Yes<br>(n=533)** | **p value**<sup>a</sup> |
|---|---|---|---|---|
| Age, years | 42.8 (39.1, 48.6) | 42.4 (38.9, 47.9) | 48.3 (42.3, 52.4) | <0.001 |
| Women | 1471 (27.2%) | 1270 (26.0%) | 201 (37.7%) | <0.001 |
| White | 5040 (93.0%) | 4578 (93.7%) | 462 (86.7%) | <0.001 |
| Married/cohabiting | 4200 (77.5%) | 3839 (78.6%) | 361 (67.7%) | <0.001 |
| Educational level |  |  |  |  |
| Higher than secondary school | 1705 (31.5%) | 1570 (32.1%) | 135 (25.3%) |  |
| Secondary school | 1488 (27.5%) | 1376 (28.2%) | 112 (21.0%) | <0.001 |
| Low secondary school or less | 2225 (41.1%) | 1939 (39.7%) | 286 (53.7%) |  |
| Occupational position |  |  |  |  |
| High | 1942 (35.8%) | 1791 (36.7%) | 151 (28.3%) |  |
| Intermediate | 2766 (51.1%) | 2515 (51.5%) | 251 (47.1%) | <0.001 |
| Low | 710 (13.1%) | 579 (11.9%) | 131 (24.6%) |  |
| Smoking status |  |  |  |  |
| Never | 2897 (53.5%) | 2616 (53.6%) | 281 (52.7%) |  |
| Former | 1824 (33.7%) | 1656 (33.9%) | 168 (31.5%) | 0.09 |
| Current | 697 (12.9%) | 613 (12.5%) | 84 (15.8%) |  |
| Alcohol consumption |  |  |  |  |
| None in the past week | 765 (14.1%) | 668 (13.7%) | 97 (18.2%) |  |
| 1-14 units/week | 3272 (60.4%) | 2975 (60.9%) | 297 (55.7%) | 0.01 |
| >14 units/week | 1381 (25.5%) | 1242 (25.4%) | 139 (26.1%) |  |
| BMI, kg/m<sup>2</sup> | 24.0 (22.2, 25.9) | 23.9 (22.1, 25.8) | 24.8 (23.0, 27.2) | <0.001 |
| Use of CNS medications | 154 (2.8%) | 127 (2.6%) | 27 (5.1%) | 0.002 |
| Multimorbidity<sup>b</sup> |  |  |  |  |
| 0 | 4479 (82.7%) | 4074 (83.4%) | 405 (76.0%) |  |
| 1 | 905 (16.7%) | 786 (16.1%) | 119 (22.3%) | <0.001 |
| ≥ 2 | 34 (0.6%) | 25 (0.5%) | 9 (1.7%) |  |
| GHQ depressive symptoms | 678 (12.6%) | 570 (11.8%) | 108 (20.4%) | <0.001 |
| MVPA<150 mins/week | 2341 (43.2%) | 2040 (41.8%) | 301 (56.5%) | <0.001 |
| Sleep duration |  |  |  |  |
| Short, ≤6 h | 1642 (30.4%) | 1462 (30.0%) | 180 (33.9%) |  |
| Optimal, 7h | 2840 (52.6%) | 2585 (53.1%) | 255 (48.0%) | 0.08 |
| Long, ≥8h | 917 (17.0%) | 821 (16.9%) | 96 (18.1%) |  |

Data are presented as median (IQR) or n (%). BMI = body mass index. CNS = central nervous system. GHQ = general health questionnaire. MVPA = moderate to vigorous physical activity. <sup>a</sup>Calculated via Mann Whitney U test (for continuous variables) or chi-square test (for categorical variables). <sup>b</sup>Number of prevalent chronic conditions among diabetes, coronary heart disease, stroke, cancer, depression, hypertension, dementia, Parkinson’s disease, chronic obstructive pulmonary disease, osteoarthritis, and rheumatoid arthritis.

### Sleep duration trajectories

Using sleep duration data from 1985-88 to 2007-09, five distinct trajectories of sleep duration were identified (figure 1 and appendix pp 4-5) and labelled as: persistent short (N=1,407; 26.0%), persistent optimal (N=2,918; 53.9%), persistent long (N=332; 6.1%), from short to optimal (N=347; 6.4%), and from optimal to long (N=414; 7.6%). Characteristics of participants by these trajectory groups are presented in appendix pp 6-7. Differences between these groups were observed for sociodemographic factors, BMI, and depressive symptoms.

**Figure 1.**
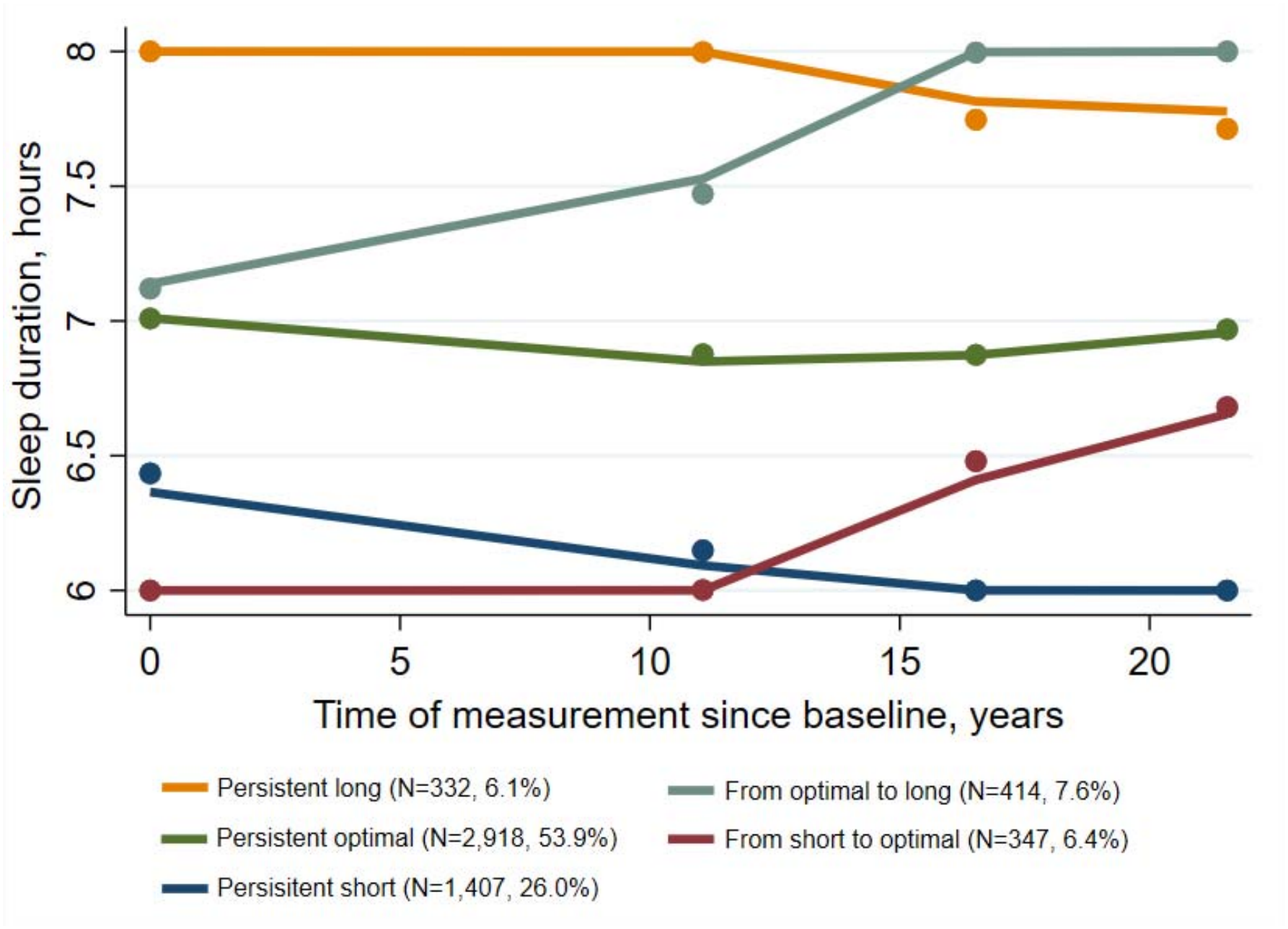
Estimated sleep duration trajectories (1985-88 to 2007-09) by group-based trajectory modeling.

### Sleep duration trajectories and incident frailty

The results of the association between sleep duration trajectories and subsequent risk of frailty are shown in table 2. Compared to participants in the persistent optimal sleep duration group, those in the persistent short group had higher risk of incident frailty (HR 1.27, 95% CI 1.04-1.55 in the fully-adjusted model, Model 3). No statistically significant associations were observed for the other four sleep duration trajectories.

**Table 2.**
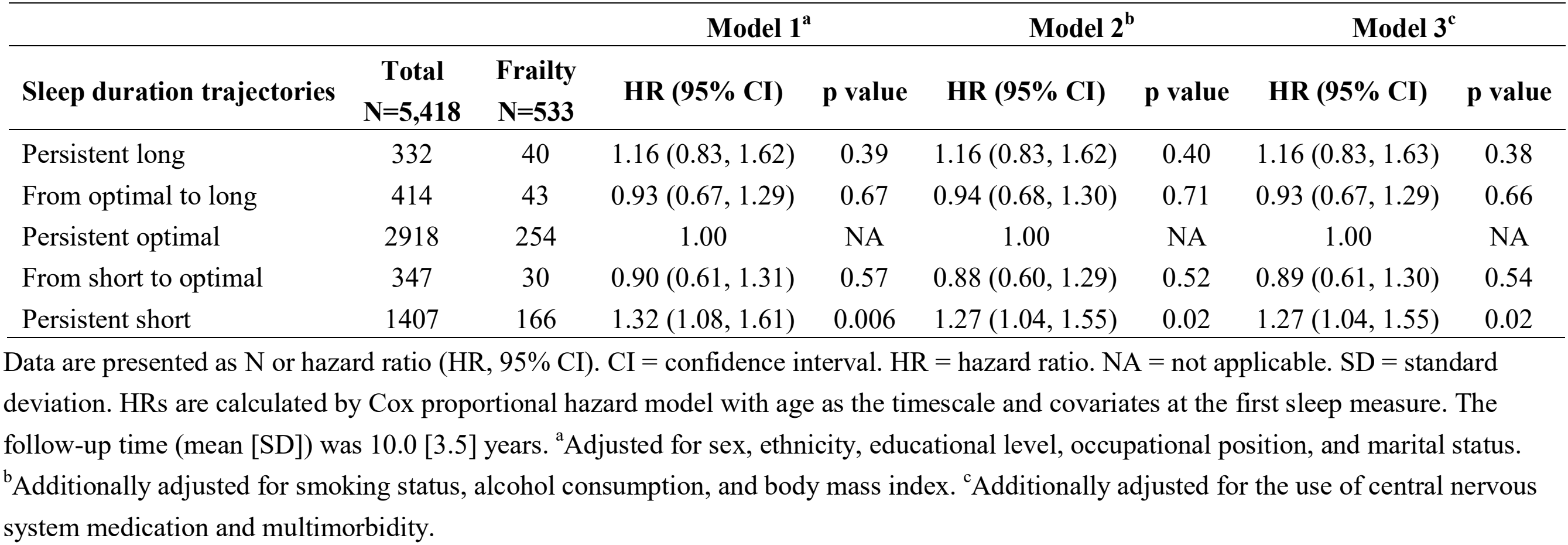
Associations of sleep duration trajectories between 1985-88 and 2007-09 with the risk of incident frailty between 2012-13 and 2019-22 (N=5,418).

### Sleep duration trajectories and incidence of each component of Fried’s frailty phenotype criterion

As presented in figure 2 and the appendix pp 8-9, compared to participants in the persistent optimal sleep duration group, those in the persistent short sleep duration group had higher risk of low grip strength (Model 3, HR 1.18, 95% CI 1.04-1.33) and slow walking speed (Model 3, HR 1.32, 95% CI 1.09-1.60), but not weight loss (Model 3, HR 1.08, 95% CI 0.89-1.33), low physical activity (Model 3, HR 0.97, 95% CI 0.85-1.10), or exhaustion (Model 3, HR 1.00, 95% CI 0.84-1.18). From short to optimal sleep duration trajectory was associated with a lower risk of low physical activity compared to persistent optimal sleep duration trajectory (Model 3, HR 0.76, 95% CI 0.59-0.97).

**Figure 2.**
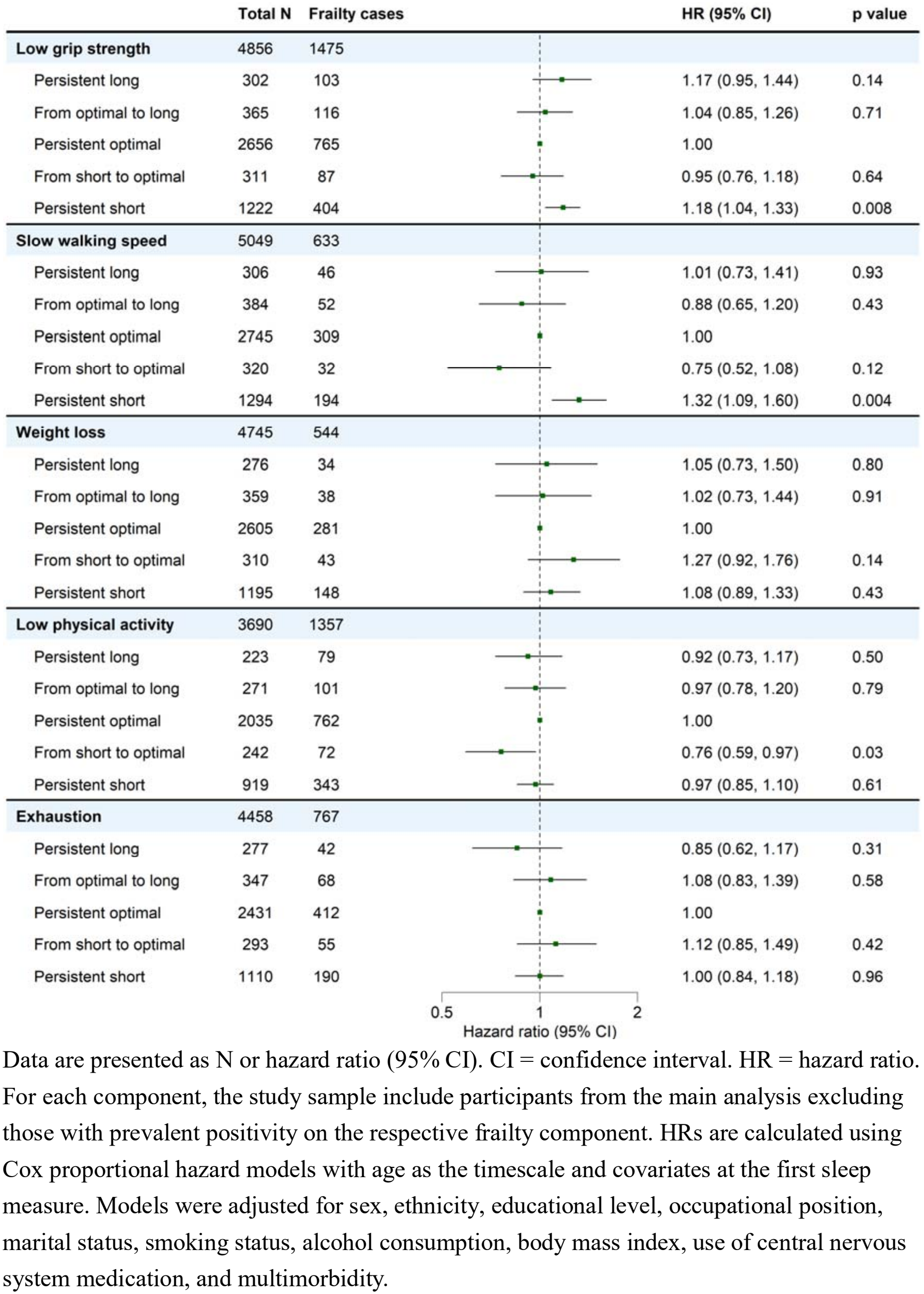
Associations of sleep duration trajectories between 1985-88 and 2007-09 with incidence of each of the five components of Fried’s frailty phenotype criterion between 2012-13 to 2019-22 (N=5,418). Data are presented as N or hazard ratio (95% CI). CI = confidence interval. HR = hazard ratio. For each component, the study sample include participants from the main analysis excluding those with prevalent positivity on the respective frailty component. HRs are calculated using Cox proportional hazard models with age as the timescale and covariates at the first sleep measure. Models were adjusted for sex, ethnicity, educational level, occupational position, marital status, smoking status, alcohol consumption, body mass index, use of central nervous system medication, and multimorbidity.

### Sensitivity analyses

Change in sleep duration (short, optimal, and long) using only the first and last available measure of sleep yielded nine transitions. Compared to participants who reported an optimal sleep duration at both these timepoints (the reference), those who reported short sleep duration at both timepoints had higher risk of subsequent frailty (Model 3, HR 1.32, 95% CI 1.02-1.71) (table 3). None of the other transitions were significantly different from the reference (table 3).

**Table 3.**
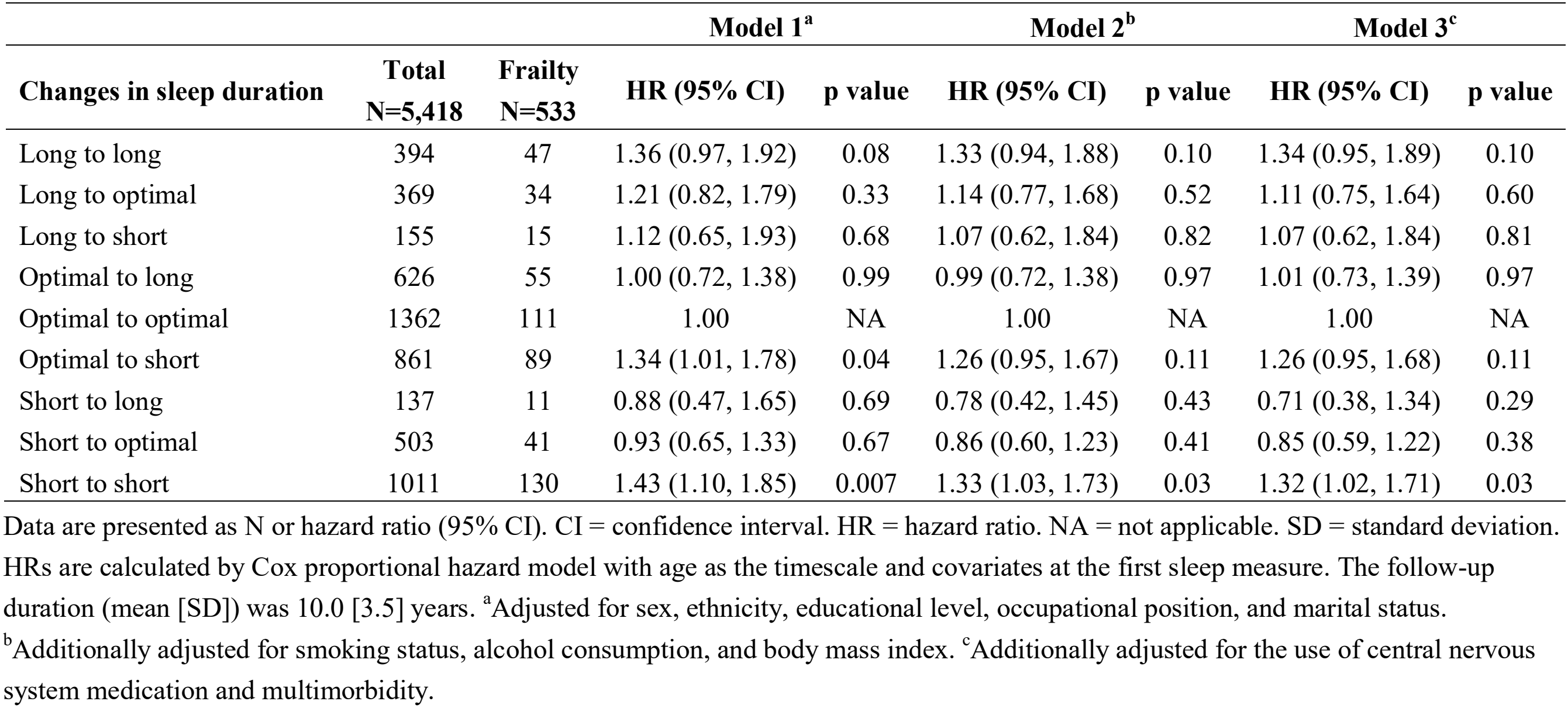
Associations of changes in sleep duration between the first and last available sleep duration measures with the risk of incident frailty between 2012-13 and 2019-22 (n=5,418).

|  |  |  | **Model 1<sup>a</sup>** |  | **Model 2<sup>b</sup>** |  | **Model 3<sup>c</sup>** |  |
| **Changes in sleep duration** | **Total<br>N=5,418** | **Frailty<br>N=533** | **HR (95% CI)** | **p value** | **HR (95% CI)** | **p value** | **HR (95% CI)** | **p value** |
|---|---|---|---|---|---|---|---|---|
| Long to long | 394 | 47 | 1.36 (0.97, 1.92) | 0.08 | 1.33 (0.94, 1.88) | 0.10 | 1.34 (0.95, 1.89) | 0.10 |
| Long to optimal | 369 | 34 | 1.21 (0.82, 1.79) | 0.33 | 1.14 (0.77, 1.68) | 0.52 | 1.11 (0.75, 1.64) | 0.60 |
| Long to short | 155 | 15 | 1.12 (0.65, 1.93) | 0.68 | 1.07 (0.62, 1.84) | 0.82 | 1.07 (0.62, 1.84) | 0.81 |
| Optimal to long | 626 | 55 | 1.00 (0.72, 1.38) | 0.99 | 0.99 (0.72, 1.38) | 0.97 | 1.01 (0.73, 1.39) | 0.97 |
| Optimal to optimal | 1362 | 111 | 1.00 | NA | 1.00 | NA | 1.00 | NA |
| Optimal to short | 861 | 89 | 1.34 (1.01, 1.78) | 0.04 | 1.26 (0.95, 1.67) | 0.11 | 1.26 (0.95, 1.68) | 0.11 |
| Short to long | 137 | 11 | 0.88 (0.47, 1.65) | 0.69 | 0.78 (0.42, 1.45) | 0.43 | 0.71 (0.38, 1.34) | 0.29 |
| Short to optimal | 503 | 41 | 0.93 (0.65, 1.33) | 0.67 | 0.86 (0.60, 1.23) | 0.41 | 0.85 (0.59, 1.22) | 0.38 |
| Short to short | 1011 | 130 | 1.43 (1.10, 1.85) | 0.007 | 1.33 (1.03, 1.73) | 0.03 | 1.32 (1.02, 1.71) | 0.03 |

Data are presented as N or hazard ratio (95% CI). CI = confidence interval. HR = hazard ratio. NA = not applicable. SD = standard deviation. HRs are calculated by Cox proportional hazard model with age as the timescale and covariates at the first sleep measure. The follow-up duration (mean [SD]) was 10.0 [3.5] years. <sup>a</sup>Adjusted for sex, ethnicity, educational level, occupational position, and marital status. <sup>b</sup>Additionally adjusted for smoking status, alcohol consumption, and body mass index. <sup>c</sup>Additionally adjusted for the use of central nervous system medication and multimorbidity.

Results on the associations between sleep duration trajectories and incident frailty remained consistent in illness-death models (appendix p 10), further adjusting for depressive symptoms (appendix p 11) or physical activity (appendix p 12), and excluding participants taking CNS medications at any sleep duration measure (appendix p 13). There was no evidence of effect modification by sex (P for interaction = 0.59) or depressive symptoms (P for interaction = 0.27). The association between persistent short sleep duration and frailty was attenuated and no longer statistically significant after adjustment for covariates at the last available sleep duration measure (Model 3, HR 1.16, 95% CI 0.94-1.42; appendix p 14).

Sleep duration (short, optimal (reference), long) measure from individual waves was not consistently associated with frailty incidence after 2007-09 (table 4) in analyses adjusted for covariates concurrent to the sleep measure. There was evidence of a potential dose-response effect in the association between number of waves where participants reported short sleep and incident frailty (table 5). More frequent report of short sleep duration in the four sleep assessment waves was associated with a higher risk of frailty (p for trend = 0.02); participants who reported short sleep duration 3-4 times had a HR for frailty of 1.29 (1.03-1.61) compared to those who never reported short sleep during the same period.

**Table 4.** Associations of sleep duration in 1985-88, 1997-99, 2002-04, and 2007-09 with the risk of incident frailty between 2012-13 and 2019-22

|  | **Total N** | **Frailty N** | **Model 1<sup>a</sup>** |  | **Model 2<sup>b</sup>** |  | **Model 3<sup>c</sup>** |  |
|  |  |  | **HR (95% CI)** | **p value** | **HR (95% CI)** | **p value** | **HR (95% CI)** | **p value** |
|---|---|---|---|---|---|---|---|---|
| **Sleep duration in 1985-88**<br>**Mean age:** 43.9±5.7y |  |  |  |  |  |  |  |  |
| Long | 917 | 96 | 1.15 (0.90, 1.45) | 0.26 | 1.12 (0.88, 1.42) | 0.34 | 1.12 (0.88, 1.42) | 0.37 |
| Optimal | 2840 | 255 | 1.00 | NA | 1.00 | NA | 1.00 | NA |
| Short | 1642 | 180 | 1.11 (0.91, 1.34) | 0.30 | 1.05 (0.87, 1.27) | 0.62 | 1.03 (0.85, 1.25) | 0.77 |
| **Sleep duration in 1997-99**<br>**Mean age:** 55.0±5.8y |  |  |  |  |  |  |  |  |
| Long | 790 | 93 | 1.08 (0.84, 1.39) | 0.54 | 1.09 (0.85, 1.40) | 0.51 | 1.07 (0.83, 1.37) | 0.61 |
| Optimal | 2146 | 196 | 1.00 | NA | 1.00 | NA | 1.00 | NA |
| Short | 2005 | 198 | 1.07 (0.87, 1.30) | 0.53 | 1.03 (0.85, 1.27) | 0.74 | 1.05 (0.86, 1.29) | 0.62 |
| **Sleep duration in 2002-04**<br>**Mean age:** 60.5±5.8y |  |  |  |  |  |  |  |  |
| Long | 907 | 93 | 1.02 (0.79, 1.31) | 0.88 | 1.03 (0.79, 1.33) | 0.84 | 1.00 (0.77, 1.29) | 0.98 |
| Optimal | 2142 | 179 | 1.00 | NA | 1.00 | NA | 1.00 | NA |
| Short | 2020 | 231 | 1.39 (1.14, 1.70) | 0.001 | 1.32 (1.07, 1.62) | 0.008 | 1.31 (1.06, 1.61) | 0.01 |
| **Sleep duration in 2007-09**<br>**Mean age:** 65.4±5.8y |  |  |  |  |  |  |  |  |
| Long | 1131 | 107 | 1.09 (0.85, 1.38) | 0.51 | 1.06 (0.83, 1.36) | 0.61 | 1.04 (0.81, 1.33) | 0.78 |
| Optimal | 2166 | 180 | 1.00 | NA | 1.00 | NA | 1.00 | NA |
| Short | 1934 | 219 | 1.30 (1.06, 1.59) | 0.01 | 1.25 (1.02, 1.53) | 0.03 | 1.20 (0.97, 1.47) | 0.09 |

Data are presented as N or hazard ratio (95% CI). CI = confidence interval. HR = hazard ratio. NA = not applicable. SD = standard deviation. HRs are calculated by Cox proportional hazard model with age as the timescale and covariates at the time of the sleep measure. Time of follow-up (mean [SD]) was defined from 2007-09 as in the main analysis, the mean being 10.0 [3.5] years for sleep duration in 1985/88, and 10.0 [3.4] years for other models. <sup>a</sup>Adjusted for sex, ethnicity, educational level, occupational position, and marital status with covariates measured at the respective wave of sleep measure. <sup>b</sup>Additionally adjusted for smoking, drinking alcohol, and body mass index. <sup>c</sup>Additionally adjusted for the use of central nervous system medication and multimorbidity.

**Table 5.** Associations of counts of having short sleep duration between 1985-88 and 2007-09 with the risk of incident frailty between 2012-13 and 2019-22, among participants with 3 or 4 sleep duration measures (n=5,217).

|  |  |  | **Model 1<sup>a</sup>** |  | **Model 2<sup>b</sup>** |  | **Model 3<sup>c</sup>** |  |
| **Number of waves when short sleep was reported** | **Total<br>N=5,217** | **Frailty<br>N=512** | **HR (95% CI)** | **p value** | **HR (95% CI)** | **p value** | **HR (95% CI)** | **p value** |
|---|---|---|---|---|---|---|---|---|
| 0 | 1930 | 170 | 1.00 | NA | 1.00 | NA | 1.00 | NA |
| 1 | 1084 | 102 | 1.13 (0.88, 1.44) | 0.34 | 1.06 (0.83, 1.36) | 0.63 | 1.06 (0.83, 1.37) | 0.63 |
| 2 | 847 | 83 | 1.20 (0.92, 1.57) | 0.17 | 1.16 (0.89, 1.52) | 0.27 | 1.18 (0.90, 1.54) | 0.23 |
| 3 or 4 | 1356 | 157 | 1.35 (1.08, 1.68) | 0.008 | 1.27 (1.02, 1.59) | 0.03 | 1.29 (1.03, 1.61) | 0.03 |
| Continuous measure | 5217 | 512 | 1.09 (1.02, 1.15) | 0.008 | 1.07 (1.01, 1.14) | 0.03 | 1.07 (1.01, 1.14) | 0.02 |

Data are presented as N or hazard ratio (95% CI). CI = confidence interval. HR = hazard ratio. NA = not applicable. SD = standard deviation. HRs are calculated by Cox proportional hazard model with age as the timescale and covariates at the first sleep measure. The follow-up duration (mean [SD]) was 10.0 [3.4] years. <sup>a</sup>Adjusted for sex, ethnicity, educational level, occupational position, and marital status. <sup>b</sup>Additionally adjusted for smoking status, alcohol consumption, and body mass index. <sup>c</sup>Additionally adjusted for the use of central nervous system medication and multimorbidity.

## Discussion

In this study, we used repeated sleep measures over 20 years and identified five distinct trajectories of sleep duration from middle to early old age: persistent short, persistent optimal, persistent long, transitioning from optimal to long, and from short to optimal. Persistent short sleep duration was found to be consistently associated with higher risk of frailty over a follow-up of 10 years. Among the five components of Fried’s frailty phenotype, persistent short sleep duration was associated with low grip strength and slow walking speed, suggesting that short sleep duration over time may be particularly relevant to motor and muscle function. Taken together, these findings suggest that long-term exposure to short sleep duration may be a potential modifiable target for frailty prevention.

Previous studies are predominantly cross-sectional and have reported associations between both short and long sleep durations and frailty.^11–13^ Evidence from longitudinal studies that examined sleep duration patterns remains limited, but results support only short or both short and long sleep to be relevant to frailty risk. Both “short-decreasing” and “long-increasing” sleep duration trajectories over 9 years were associated with a higher probability of frailty in a Mexican study.^14^ Chua and colleagues used data on Chinese adults living in Singapore to show that both short and long sleep durations in midlife were associated with a higher risk of frailty, assessed using an adapted version of Fried’s frailty phenotype, irrespective of subsequent sleep changes over approximately 12 years.^16^ In a Chinese study, a trajectory characterized by persistent short sleep was associated with higher odds of frailty compared to persistent optimal sleep duration.^15^ Another study that examined concurrent changes in sleep and frailty over a 4-year period showed more rapid declines in sleep duration were associated with accelerated progression of frailty.^23^

Our findings extend this literature by suggesting that persistent short sleep duration across 20 years from middle to early old age is associated with a higher risk of incident frailty over a subsequent 10-year period. To our knowledge, this is the first study to combine repeated assessment of sleep duration over two decades with long-term follow-up for frailty incidence. These findings using trajectories were confirmed in the analysis of sleep duration changes between the first and last sleep assessment and the analysis of accumulation of exposure to short sleep. Taken together, these results do not suggest the trajectory findings to be driven by later sleep measures, but instead that the associations between persistent short sleep and frailty may reflect an accumulation of risk over time. Unlike the study by Chua and colleagues on Chinese adults living in Singapore,^16^ we did not observe associations between changes in sleep duration over time and subsequent frailty. Differences in sleep assessment might partly explain this discrepancy, including the assessment of nighttime sleep in our study versus use of 24-hour sleep, and changes of 2 hours or more between two assessments in the study by Chua and colleagues.^16^ Differences in frailty assessment might also contribute, as Chua and colleagues used a modified version of Fried’s phenotype that excluded low physical activity to assess frailty.^16^

In contrast to some previous studies,^14,16^ we found no clear evidence of an association between persistent long sleep duration or a transition to long sleep duration and incident frailty. Several methodological differences might account for this discrepancy, including the duration of sleep assessment and time to incident frailty, the instrument used for frailty measurement, and the definition of long sleep. Previous studies have used thresholds for long sleep ranging from more than 8 hours to 10 hours or longer. A small number of participants reported sleeping 9 or more hours of sleep in our study so a threshold of 8 hours or more was used, potentially limiting our ability to distinguish moderately long sleep from more extreme durations. As long sleep duration is thought to be a marker of underlying disease processes,^24^ we used a 5-year gap between the last sleep measure and ascertainment of incident frailty. Further longitudinal studies are warranted to decipher the association of long sleep duration with frailty risk.

Among the individual components of Fried’s frailty phenotype, persistent short sleep duration was associated with a higher risk of weak grip strength and slow walking speed, but not unintentional weight loss, low physical activity, and exhaustion. The component-specific pattern suggests that the impact of short sleep duration may be particularly relevant for motor and muscle function. This is consistent with previous studies that have shown insufficient and short sleep to be related to poor physical functions,^25,26^ reduced muscle strength,^27^ and higher sarcopenia risk.^28^ These results, combined with prior literature, may help understand the potential mechanisms underlying the link between short sleep duration and frailty.

Several pathways could plausibly link short sleep to frailty. Short sleep may affect hormonal and metabolic processes involved in muscle protein synthesis and maintenance,^29^ while also contributing to fatigue, inflammation processes, impaired glucose metabolism, and reduced physical activity and performance,^30^ thereby leading to progressive functional decline and frailty. Moreover, in additional analyses, we observed that, when adjusting on covariates measured at the last sleep duration assessment, the association between persistent short sleep and incident frailty was attenuated after adjustment for lifestyle behaviors and no longer significant after adjustment for multimorbidity and CNS medication. These results suggest that the link between long-term sleep duration and frailty may also be partly mediated by behaviors and diseases development.

Our study showing that persistent short sleep from middle to early old age is associated with higher risk of frailty in later life highlights the importance of considering sleep duration as early as midlife and the need to account for its cumulative patterns over time for assessment of impact on frailty risk. In clinical practice, reports of persistent short sleep could help identify individuals who might benefit from closer monitoring of sleep problems and physical functioning. More broadly, our findings suggest that sleep may play a role in aging outcomes such as frailty. Future studies should determine whether interventions targeting sleep duration could help prevent or delay frailty onset.

A major strength of our study was the prospective longitudinal design, with repeated sleep measures over 20 years starting in midlife, and subsequent 10-year follow-up for frailty incidence. Additional strengths include the use of the well-established Fried’s frailty phenotype,^2^ the investigation of individual frailty components, and the analytic approach consisting of trajectories with time-to-event analyses, adjustment for a broad range of potential confounders, and several sensitivity and post-hoc analyses to examine robustness of the results.

Some limitations also need to be acknowledged. First, sleep duration data were self-reported, which might introduce recall and misclassification bias. Second, our analysis is based on sleep duration ignoring other sleep components such as timing or quality. Further studies should investigate the multiple dimensions of sleep in relation to frailty. Third, two of the frailty components were self-reported while the others used objective measures, leading potentially to misclassification bias for the self-reported measures which might explain the lack of associations for exhaustion and low physical activity components. Finally, the study population was composed of British civil servants, predominantly White, limiting the generalizability of findings to other settings. Replication in more diverse populations is therefore warranted.

In conclusion, our study showed that 20-year persistent short sleep duration starting from midlife was associated with a higher risk of incident frailty over a 10-year follow-up. This highlights the potential importance of long-term monitoring of sleep duration from midlife for frailty risk at older ages.

## Contributors

WZ did the statistical analysis, wrote the first draft and revised it as needed. CC and SS did the conceptualization, methodology, and article review, approved the final version of the manuscript, had full access to the data, and ensured the accuracy and integrity of the data. All coauthors participated the manuscript revision.

## Data sharing

Whitehall II data cannot be shared publicly because of constraints dictated by the study’s ethics approval and IRB restrictions. The Whitehall II data are available for sharing within the scientific community. Researchers can apply for data access at https://portal.dementiasplatform.uk/.

## Acknowledgments

We thank all of the participating civil service departments and their welfare, personnel, and establishment officers; the British Occupational Health and Safety Agency; the British Council of Civil Service Unions; all participating civil servants in the Whitehall II study and participants in the UK Biobank cohort study; and all members of the Whitehall II study team. The Whitehall II study has been supported by grants from the National Institute on Aging, NIH (R01AG056477, R01AG062553); UK Medical Research Council (R024227, S011676), and the Wellcome Trust (221854/Z/20/Z). SS and CC are funded by the European Union (ERC grant number 101043884). SS is also supported by the Fondation Alzheimer and the Fondation Vaincre Alzheimer, ASM and BL by France 2030 ANR-23-PAVH-0006.

