## Supplementary material for "Associations between 20-year sleep duration trajectories from middle to early old age and risk of incident frailty"

**Supplemental Online Content**

### **Methodology**

### **Assessment of frailty**

Grip strength, walking speed, and weight loss were assessed by trained nurses, and physical activity and exhaustion were assessed by questionnaire.

- **Low grip strength** was assessed using a Smedley hand grip dynamometer and defined as ≤29 kg, ≤30 kg, or ≤32 kg for men with a body mass index (BMI) ≤24 kg/m^2^, between 24.1-28 kg/m^2^, or >28 kg/m^2^, respectively. For women, low grip strength was defined as ≤17 kg, ≤17.3 kg, ≤18 kg, or ≤21 kg for BMI ≤23 kg/m^2^, between 23.1-26 kg/m^2^, between 26.1-29 kg/m^2^, or >29 kg/m^2^, respectively.
- **Slow walking speed** was defined as a walking time ≥3.73 seconds for men (women) with height ≤173 (≤159) cm and ≥3.20 seconds for men (women) with height >173 (>159) cm, based on an 8-feet walk.
- **Weight loss** was defined as unintentional weight loss of at least 5% over the previous year according to the Fried criterion.^1^ Because weight was measured approximately every 5 years, we used a cut-off of 10% body weight loss, consistent with prior studies.^2^
- **Low physical activity** was defined as an energy expenditure of <383 kcal/week for men and <270 kcal/week for women. This was based on responses to a questionnaire on duration and frequency of participation in 20 physical activities (e.g., gardening, cycling, housework, dancing), where the energy expenditure was calculated after assigning a metabolic equivalent value to each activity.
- **Exhaustion** was assessed using 2 items from the Center for Epidemiology Studies Depression (CES-D) scale^3^: “I felt that everything I did was an effort in the last week” and “I could not get going in the last week.” Participants who answered “occasionally or moderate amount of the time (3–4 days)” or “most or all of the time (5–7 days)” to any of these items were classified as exhausted.

**eTable 1. Estimates of sleep duration trajectories****: model fit statistics (N=5,418).**

| **Number of class** | **Trajectory shape^a^** | **Allocated Group Membership** | **BIC (sample)** | **AIC** | **Average posterior probability** | **Entropy** |
| --- | --- | --- | --- | --- | --- | --- |
| 2 | 1 | 36.9% | -25132.90 | -25113.11 | 0.91 | 0.766 |
|  | 1 | 63.1% |  |  | 0.95 |  |
| 3 | 1 | 21.9% | -24381.19 | -24351.50 | 0.93 | 0.887 |
|  | 1 | 63.7% |  |  | 0.96 |  |
|  | 1 | 14.4% |  |  | 0.89 |  |
| 4 | 1 | 22.5% | -24288.87 | -24249.29 | 0.87 | 0.669 |
|  | 1 | 16.6% |  |  | 0.69 |  |
|  | 1 | 49.3% |  |  | 0.85 |  |
|  | 1 | 11.5% |  |  | 0.85 |  |
| 2 | 2 | 36.2% | -25051.38 | -25024.99 | 0.93 | 0.766 |
|  | 2 | 63.8% |  |  | 0.94 |  |
| 3 | 2 | 23.3% | -24343.81 | -24304.22 | 0.93 | 0.856 |
|  | 2 | 62.4% |  |  | 0.95 |  |
|  | 2 | 14.3% |  |  | 0.87 |  |
| 4 | 2 | 26.3% | -24203.72 | -24150.94 | 0.86 | 0.798 |
|  | 2 | 8.4% |  |  | 0.74 |  |
|  | 2 | 53.9% |  |  | 0.93 |  |
|  | 2 | 11.3% |  |  | 0.88 |  |
| **5** | **2** | **26.0%** | **-24006.77** | **-23940.79** | **0.87** | **0.876** |
|  | **2** | **6.4%** |  |  | **0.80** |  |
|  | **2** | **53.9%** |  |  | **0.97** |  |
|  | **2** | **6.1%** |  |  | **0.80** |  |
|  | **2** | **7.6%** |  |  | **0.88** |  |
| 5 | 1 | 22.1% | -24081.70 | -24025.62 | 0.89 | 0.792 |
|  | 1 | 7.0% |  |  | 0.74 |  |
|  | 1 | 6.0% |  |  | 0.81 |  |
|  | 2 | 57.2% |  |  | 0.96 |  |
|  | 2 | 7.7% |  |  | 0.88 |  |
| 5 | 1 | 22.1% | -24068.61 | -24009.23 | 0.89 | 0.799 |
|  | 1 | 6.8% |  |  | 0.74 |  |
|  | 2 | 57.2% |  |  | 0.96 |  |
|  | 2 | 6.2% |  |  | 0.80 |  |
|  | 2 | 7.7% |  |  | 0.89 |  |
| **eTable 1 continued.** | | | | | | |
| **Number of class** | **Trajectory shape^a^** | **Allocated Group Membership** | **BIC (sample)** | **AIC** | **Average posterior probability** | **Entropy** |
| 5 | 2 | 14.0% | -24028.21 | -23965.53 | 0.86 | 0.738 |
|  | 2 | 6.7% |  |  | 0.78 |  |
|  | 2 | 52.8% |  |  | 0.95 |  |
|  | 2 | 13.3% |  |  | 0.81 |  |
|  | 1 | 13.2% |  |  | 0.87 |  |
| 6 | 2 | 21.3% | -23958.91 | -23883.04 | 0.84 | 0.716 |
|  | 2 | 11.3% |  |  | 0.71 |  |
|  | 2 | 6.8% |  |  | 0.83 |  |
|  | 2 | 45.5% |  |  | 0.89 |  |
|  | 2 | 5.9% |  |  | 0.72 |  |
|  | 1 | 9.2% |  |  | 0.85 |  |
| 6 | 2 | 21.3% | -23972.69 | -23900.11 | 0.83 | 0.710 |
|  | 2 | 10.2% |  |  | 0.73 |  |
|  | 2 | 6.7% |  |  | 0.82 |  |
|  | 2 | 49.2% |  |  | 0.90 |  |
|  | 1 | 3.0% |  |  | 0.78 |  |
|  | 1 | 9.5% |  |  | 0.82 |  |
| 6 | 2 | 14.0% | -23948.52 | -23879.25 | 0.87 | 0.696 |
|  | 2 | 4.0% |  |  | 0.80 |  |
|  | 2 | 47.6% |  |  | 0.92 |  |
|  | 1 | 7.9% |  |  | 0.71 |  |
|  | 1 | 14.2% |  |  | 0.81 |  |
|  | 1 | 12.3% |  |  | 0.85 |  |
| Model with order (2 2 2 2 2) is the best-fit model (highlighted with bold font). Only models with reliable estimates were presented in the table. Models with 5 or 6 class that didn’t produce reliable estimates were not shown, such as order (1 1 1 1 1), order (2 2 2 1 1), order (2 2 2 2 2 2), order (2 2 1 1 1 1), order (2 1 1 1 1 1), etc. ^a^The trajectory shape was assumed to be linear (1) or quadratic (2). AIC = Akaike Information Criterion. BIC = Bayesian Information Criterion. | | | | | | |

### **eTable 2. Characteristics of participants at baseline (1985-88) by sleep duration trajectories (N=5,418).**

|  | **Persistent optimal**  **(N=2,918)** | **Persistent long**  **(N=332)** | **From optimal to long**  **(N=414)** | **From short to optimal**  **(N=347)** | **Persistent short**  **(N=1,407)** | **p value^a^** |
| --- | --- | --- | --- | --- | --- | --- |
| Age, years | 42.5 (38.9, 48.4) | 44.3 (40.1, 49.8) | 45.4 (40.8, 50.3) | 43.5 (40.0, 47.8) | 42.5 (38.4, 48.2) | <0.001 |
| Women | 760 (26.0%) | 105 (31.6%) | 102 (24.6%) | 89 (25.6%) | 415 (29.5%) | 0.03 |
| White | 2747 (94.1%) | 296 (89.2%) | 392 (94.7%) | 324 (93.4%) | 1281 (91.0%) | <0.001 |
| Married/cohabiting | 2317 (79.4%) | 250 (75.3%) | 327 (79.0%) | 269 (77.5%) | 1037 (73.7%) | 0.001 |
| Educational level | | | | | | |
| Higher than secondary school | 956 (32.8%) | 118 (35.5%) | 122 (29.5%) | 95 (27.4%) | 414 (29.4%) | 0.04 |
| Secondary school | 781 (26.8%) | 96 (28.9%) | 103 (24.9%) | 105 (30.3%) | 403 (28.6%) |  |
| Low secondary school or less | 1181 (40.5%) | 118 (35.5%) | 189 (45.7%) | 147 (42.4%) | 590 (41.9%) |  |
| Occupational position | | | | | | |
| High | 1117 (38.3%) | 126 (38.0%) | 163 (39.4%) | 126 (36.3%) | 410 (29.1%) | <0.001 |
| Intermediate | 1455 (49.9%) | 158 (47.6%) | 206 (49.8%) | 181 (52.2%) | 766 (54.4%) |  |
| Low | 346 (11.9%) | 48 (14.5%) | 45 (10.9%) | 40 (11.5%) | 231 (16.4%) |  |
| Smoking status | | | | | | |
| Never | 1549 (53.1%) | 192 (57.8%) | 219 (52.9%) | 177 (51.0%) | 760 (54.0%) | 0.05 |
| Former | 1015 (34.8%) | 104 (31.3%) | 135 (32.6%) | 107 (30.8%) | 463 (32.9%) |  |
| Current | 354 (12.1%) | 36 (10.8%) | 60 (14.5%) | 63 (18.2%) | 184 (13.1%) |  |
| Alcohol consumption | | | | | | |
| Never | 399 (13.7%) | 51 (15.4%) | 53 (12.8%) | 45 (13.0%) | 217 (15.4%) | 0.78 |
| 1-14 units per week | 1767 (60.6%) | 198 (59.6%) | 248 (59.9%) | 212 (61.1%) | 847 (60.2%) |  |
| >14 units per week | 752 (25.8%) | 83 (25.0%) | 113 (27.3%) | 90 (25.9%) | 343 (24.4%) |  |
| **eTable 2 continued.** | | | | | | |
|  | **Persistent optimal**  **(N=2,918)** | **Persistent long**  **(N=332)** | **From optimal to long**  **(N=414)** | **From short to optimal**  **(N=347)** | **Persistent short**  **(N=1,407)** | **p value^a^** |
| BMI, kg/m^2^ | 23.9 (22.1, 25.8) | 23.9 (22.1, 26.1) | 23.8 (22.0, 25.9) | 24.2 (22.5, 26.2) | 24.1 (22.2, 26.2) | 0.02 |
| Use of CNS medications | 73 (2.5%) | 9 (2.7%) | 15 (3.6%) | 12 (3.5%) | 45 (3.2%) | 0.51 |
| Multimorbidity^b^ | | | | | | |
| 0 | 2409 (82.6%) | 280 (84.3%) | 344 (83.1%) | 288 (83.0%) | 1158 (82.3%) | 0.92 |
| 1 | 490 (16.8%) | 50 (15.1%) | 67 (16.2%) | 59 (17.0%) | 239 (17.0%) |  |
| ≥ 2 | 19 (0.7%) | 2 (0.6%) | 3 (0.7%) | 0 | 10 (0.7%) |  |
| GHQ depressive symptoms | 328 (11.3%) | 36 (10.9%) | 56 (13.6%) | 50 (14.4%) | 208 (14.9%) | 0.01 |
| MVPA<150 mins/week | 1246 (42.7%) | 147 (44.3%) | 177 (42.8%) | 150 (43.2%) | 621 (44.1%) | 0.91 |

Data are presented as median (IQR) or N (%). BMI = body mass index. CNS = central nervous system. GHQ = general health questionnaire. MVPA = moderate to vigorous physical activity. ^a^Calculated via Kruskal-Wallis test (for continuous variables) or chi-square test (for categorical variables). ^b^Number of prevalent chronic conditions among diabetes, coronary heart disease, stroke, cancer, depression, hypertension, dementia, Parkinson’s disease, chronic obstructive pulmonary disease, osteoarthritis, and rheumatoid arthritis.

### **eTable 3. Associations of sleep duration trajectories between 1985-88 and 2007-09 with incidence of each of the five components of the Fried frailty phenotype criterion between 2012-13 to 2019-22.**

|  |  |  | **Model 1^a^** | | **Model 2^b^** | | **Model 3^c^** | |
| --- | --- | --- | --- | --- | --- | --- | --- | --- |
| **Sleep duration trajectories** | **Total N** | **Cases N** | **HR (95% CI)** | **p value** | **HR (95% CI)** | **p value** | **HR (95% CI)** | **p value** |
| **Low grip strength** | 4856 | 1475 |  |  |  |  |  |  |
| Persistent long | 302 | 103 | 1.16 (0.94, 1.42) | 0.17 | 1.15 (0.93, 1.41) | 0.19 | 1.17 (0.95, 1.44) | 0.14 |
| From optimal to long | 365 | 116 | 1.05 (0.86, 1.27) | 0.65 | 1.04 (0.86, 1.27) | 0.67 | 1.04 (0.85, 1.26) | 0.71 |
| Persistent optimal | 2656 | 765 | 1.00 | NA | 1.00 | NA | 1.00 | NA |
| From short to optimal | 311 | 87 | 0.96 (0.77, 1.20) | 0.72 | 0.95 (0.76, 1.19) | 0.65 | 0.95 (0.76, 1.18) | 0.64 |
| Persistent short | 1222 | 404 | 1.21 (1.07, 1.36) | 0.002 | 1.18 (1.05, 1.34) | 0.006 | 1.18 (1.04, 1.33) | 0.008 |
| **Slow walking speed** | 5049 | 633 |  |  |  |  |  |  |
| Persistent long | 306 | 46 | 1.13 (0.83, 1.55) | 0.44 | 1.12 (0.82, 1.53) | 0.48 | 1.01 (0.73, 1.41) | 0.93 |
| From optimal to long | 384 | 52 | 0.89 (0.66, 1.20) | 0.46 | 0.90 (0.66, 1.21) | 0.47 | 0.88 (0.65, 1.20) | 0.43 |
| Persistent optimal | 2745 | 309 | 1.00 | NA | 1.00 | NA | 1.00 | NA |
| From short to optimal | 320 | 32 | 0.76 (0.53, 1.10) | 0.15 | 0.75 (0.52, 1.08) | 0.13 | 0.75 (0.52, 1.08) | 0.12 |
| Persistent short | 1294 | 194 | 1.32 (1.10, 1.58) | 0.003 | 1.30 (1.08, 1.56) | 0.005 | 1.32 (1.09, 1.60) | 0.004 |
| **Weight loss** | 4745 | 544 |  |  |  |  |  |  |
| Persistent long | 276 | 34 | 1.06 (0.74, 1.52) | 0.74 | 1.05 (0.74, 1.51) | 0.77 | 1.05 (0.73, 1.50) | 0.80 |
| From optimal to long | 359 | 38 | 1.00 (0.71, 1.40) | 0.99 | 1.02 (0.72, 1.43) | 0.91 | 1.02 (0.73, 1.44) | 0.91 |
| Persistent optimal | 2605 | 281 | 1.00 | NA | 1.00 | NA | 1.00 | NA |
| From short to optimal | 310 | 43 | 1.27 (0.92, 1.75) | 0.15 | 1.27 (0.92, 1.76) | 0.14 | 1.27 (0.92, 1.76) | 0.14 |
| Persistent short | 1195 | 148 | 1.11 (0.91, 1.36) | 0.30 | 1.08 (0.89, 1.32) | 0.44 | 1.08 (0.89, 1.33) | 0.43 |
| **eTable 3 continued.** | | | | | | | | |
|  |  |  | **Model 1^a^** | | **Model 2^b^** | | **Model 3^c^** | |
| **Sleep duration trajectories** | **Total N** | **Cases N** | **HR (95% CI)** | **p value** | **HR (95% CI)** | **p value** | **HR (95% CI)** | **p value** |
| **Low physical activity** | 3690 | 1357 |  |  |  |  |  |  |
| Persistent long | 223 | 79 | 0.88 (0.70, 1.12) | 0.30 | 0.90 (0.71, 1.15) | 0.41 | 0.92 (0.73, 1.17) | 0.50 |
| From optimal to long | 271 | 101 | 0.99 (0.80, 1.22) | 0.91 | 0.99 (0.80, 1.22) | 0.94 | 0.97 (0.78, 1.20) | 0.79 |
| Persistent optimal | 2035 | 762 | 1.00 | NA | 1.00 | NA | 1.00 | NA |
| From short to optimal | 242 | 72 | 0.75 (0.59, 0.95) | 0.02 | 0.75 (0.59, 0.96) | 0.02 | 0.76 (0.59, 0.97) | 0.03 |
| Persistent short | 919 | 343 | 0.98 (0.86, 1.11) | 0.77 | 0.96 (0.85, 1.10) | 0.58 | 0.97 (0.85, 1.10) | 0.61 |
| **Exhaustion** | 4458 | 767 |  |  |  |  |  |  |
| Persistent long | 277 | 42 | 0.84 (0.61, 1.15) | 0.27 | 0.84 (0.61, 1.15) | 0.28 | 0.85 (0.62, 1.17) | 0.31 |
| From optimal to long | 347 | 68 | 1.07 (0.83, 1.39) | 0.59 | 1.08 (0.83, 1.40) | 0.56 | 1.08 (0.83, 1.39) | 0.58 |
| Persistent optimal | 2431 | 412 | 1.00 | NA | 1.00 | NA | 1.00 | NA |
| From short to optimal | 293 | 55 | 1.12 (0.84, 1.48) | 0.44 | 1.11 (0.84, 1.48) | 0.45 | 1.12 (0.85, 1.49) | 0.42 |
| Persistent short | 1110 | 190 | 1.00 (0.84, 1.18) | 0.97 | 1.00 (0.84, 1.19) | 0.99 | 1.00 (0.84, 1.18) | 0.96 |

Data are presented as N or hazard ratio (95% CI). HRs are calculated by Cox proportional hazard model with age as the timescale and covariates at the first sleep measure. Time of follow-up was defined from 2007-09 as in the main analysis, the mean [SD] being 8.7 [3.8] years, 9.7 [3.7] years, 9.9 [3.5] years, 8.3 [4.0] years, 9.9 [3.6] years for low grip strength, slow walking speed, weight loss, low physical activity, and exhaustion, respectively. ^a^Adjusted for sex, ethnicity, educational level, occupational position, and marital status. ^b^Additionally adjusted for smoking status, alcohol consumption, and body mass index. ^c^Additionally adjusted for the use of central nervous system medications and multimorbidity. CI = confidence interval. HR = hazard ratio. NA = Not applicable. SD = standard deviation.

**eTable 4. Associations of sleep duration trajectories between 1985-88 and 2007-09 with the risk of frailty, results of the illness-death model (N=5,412).**

|  |  |  | **Model 1^a^** | | **Model 2^b^** | | **Model 3^c^** | |
| --- | --- | --- | --- | --- | --- | --- | --- | --- |
| **Sleep duration trajectories** | **Total**  **N=5,412** | **Frailty**  **N=532** | **HR (95% CI)** | **p value** | **HR (95% CI)** | **p value** | **HR (95% CI)** | **p value** |
| Persistent long | 332 | 40 | 1.14 (0.82, 1.59) | 0.44 | 1.08 (0.77, 1.51) | 0.65 | 1.12 (0.80, 1.56) | 0.52 |
| From optimal to long | 413 | 42 | 1.00 (0.91, 1.10) | 0.98 | 0.97 (0.70, 1.34) | 0.85 | 0.96 (0.69, 1.35) | 0.83 |
| Persistent optimal | 2914 | 254 | 1.00 | NA | 1.00 | NA | 1.00 | NA |
| From short to optimal | 347 | 30 | 0.80 (0.54, 1.19) | 0.27 | 0.78 (0.53, 1.15) | 0.21 | 0.79 (0.54, 1.17) | 0.24 |
| Persistent short | 1406 | 166 | 1.31 (1.08, 1.59) | 0.007 | 1.26 (1.03, 1.54) | 0.02 | 1.28 (1.05, 1.56) | 0.01 |
| Data are presented as N or hazard ratio (95% CI). HRs are calculated by illness-death model with age as the timescale and covariates at the first sleep measure. The follow-up time (mean [SD]) was 10.0 [3.5] years. ^a^Adjusted for sex, ethnicity, educational level, occupational position, and marital status. ^b^Additionally adjusted for smoking status, alcohol consumption, and body mass index. ^c^Additionally adjusted for the use of central nervous system medications and multimorbidity. CI = confidence interval. HR = hazard ratio. NA = Not applicable. SD = standard deviation. | | | | | | | | |

### **eTable 5. Associations of sleep duration trajectories between 1985-88 and 2007-09 with the risk of frailty, by further adjusting for depressive symptoms (N=5,381).**

|  |  |  | **Model 1^a^** | | **Model 2^b^** | | **Model 3^c^** | | **Model 4^d^** | |
| --- | --- | --- | --- | --- | --- | --- | --- | --- | --- | --- |
| **Sleep duration trajectories** | **Total**  **N=5,318** | **Frailty N=530** | **HR (95% CI)** | **p value** | **HR (95% CI)** | **p value** | **HR (95% CI)** | **p value** | **HR (95% CI)** | **p value** |
| Persistent long | 329 | 40 | 1.15 (0.82, 1.61) | 0.41 | 1.16 (0.83, 1.62) | 0.39 | 1.17 (0.83, 1.64) | 0.37 | 1.15 (0.82, 1.61) | 0.43 |
| From optimal to long | 411 | 42 | 0.91 (0.66, 1.26) | 0.57 | 0.92 (0.66, 1.28) | 0.61 | 0.90 (0.65, 1.26) | 0.55 | 0.89 (0.64, 1.24) | 0.50 |
| Persistent optimal | 2896 | 254 | 1.00 | NA | 1.00 | NA | 1.00 | NA | 1.00 | NA |
| From short to optimal | 347 | 30 | 0.89 (0.61, 1.29) | 0.53 | 0.87 (0.60, 1.28) | 0.49 | 0.88 (0.60, 1.29) | 0.51 | 0.86 (0.59, 1.26) | 0.44 |
| Persistent short | 1398 | 164 | 1.30 (1.07, 1.59) | 0.01 | 1.25 (1.02, 1.52) | 0.03 | 1.25 (1.03, 1.53) | 0.03 | 1.22 (1.00, 1.49) | 0.05 |
| Data are presented as N or hazard ratio (95% CI). HRs are calculated by Cox proportional hazard model with age as the timescale and covariates at the first sleep measure. The follow-up time (mean [SD]) was 10.0 [3.5] years. ^a^Adjusted for sex, ethnicity, educational level, occupational position, and marital status. ^b^Additionally adjusted for smoking status, alcohol consumption, and body mass index. ^c^Additionally adjusted for the use of central nervous system medications and multimorbidity. ^d^Additionally adjusted for current depressive symptoms. CI = confidence interval. HR = hazard ratio. NA = Not applicable. SD = standard deviation. | | | | | | | | | | |

### **eTable 6. Associations of sleep duration trajectories between 1985-88 and 2007-09 with the risk of frailty, by further adjusting for physical activity (N=5,418).**

|  |  |  | **Model 1^a^** | | **Model 2^b^** | | **Model 3^c^** | | **Model 4^d^** | |
| --- | --- | --- | --- | --- | --- | --- | --- | --- | --- | --- |
| **Sleep duration trajectories** | **Total**  **N=5,418** | **Frailty N=533** | **HR (95% CI)** | **p value** | **HR (95% CI)** | **p value** | **HR (95% CI)** | **p value** | **HR (95% CI)** | **p value** |
| Persistent long | 332 | 40 | 1.16 (0.83, 1.62) | 0.39 | 1.16 (0.83, 1.62) | 0.40 | 1.16 (0.83, 1.63) | 0.38 | 1.16 (0.83, 1.62) | 0.40 |
| From optimal to long | 414 | 43 | 0.93 (0.67, 1.29) | 0.67 | 0.94 (0.68, 1.30) | 0.71 | 0.93 (0.67, 1.29) | 0.66 | 0.90 (0.65, 1.25) | 0.53 |
| Persistent optimal | 2918 | 254 | 1.00 | NA | 1.00 | NA | 1.00 | NA | 1.00 | NA |
| From short to optimal | 347 | 30 | 0.90 (0.61, 1.31) | 0.57 | 0.88 (0.60, 1.29) | 0.52 | 0.89 (0.61, 1.30) | 0.54 | 0.89 (0.61, 1.30) | 0.54 |
| Persistent short | 1407 | 166 | 1.32 (1.08, 1.61) | 0.006 | 1.27 (1.04, 1.55) | 0.02 | 1.27 (1.04, 1.55) | 0.02 | 1.28 (1.05, 1.56) | 0.02 |
| Data are presented as N or hazard ratio (95% CI). HRs are calculated by Cox proportional hazard model with age as the timescale and covariates at the first sleep measure. The follow-up time (mean [SD]) is 10.0 [3.5] years. ^a^Adjusted for sex, ethnicity, educational level, occupational position, and marital status. ^b^Additionally adjusted for smoking status, alcohol consumption, and body mass index. ^c^Additionally adjusted for the use of central nervous system medications and multimorbidity. ^d^Additionally adjusted for physical activity. CI = confidence interval. HR = hazard ratio. NA = Not applicable. SD = standard deviation. | | | | | | | | | | |

### **eTable 7. Associations of sleep duration trajectories between 1985-88 and 2007-09 with the risk of frailty, by further excluding participants taking CNS medications at any sleep duration measure (N=4,890).**

|  |  |  | **Model 1^a^** | | **Model 2^b^** | | **Model 3^c^** | |
| --- | --- | --- | --- | --- | --- | --- | --- | --- |
| **Sleep duration trajectories** | **Total**  **N=4,890** | **Frailty N=444** | **HR (95% CI)** | **p value** | **HR (95% CI)** | **p value** | **HR (95% CI)** | **p value** |
| Persistent long | 299 | 31 | 1.05 (0.72, 1.54) | 0.79 | 1.04 (0.71, 1.53) | 0.83 | 1.06 (0.72, 1.56) | 0.76 |
| From optimal to long | 368 | 37 | 1.00 (0.70, 1.42) | 0.99 | 1.02 (0.72, 1.46) | 0.90 | 1.02 (0.71, 1.45) | 0.93 |
| Persistent optimal | 2650 | 208 | 1.00 | NA | 1.00 | NA | 1.00 | NA |
| From short to optimal | 313 | 24 | 0.89 (0.58, 1.36) | 0.59 | 0.83 (0.54, 1.28) | 0.40 | 0.84 (0.55, 1.29) | 0.43 |
| Persistent short | 1260 | 144 | 1.46 (1.17, 1.81) | 0.001 | 1.38 (1.11, 1.72) | 0.004 | 1.38 (1.11, 1.72) | 0.004 |
| Data are presented as N or hazard ratio (95% CI). HRs are calculated by Cox proportional hazard model with age as the timescale and covariates at the first sleep measure. The follow-up time (mean [SD]) is 10.0 [3.4] years. ^a^Adjusted for sex, ethnicity, educational level, occupational position, and marital status. ^b^Additionally adjusted for smoking status, alcohol consumption, and body mass index. ^c^Additionally adjusted for multimorbidity. CI = confidence interval. CNS = central nervous system. HR = hazard ratio. NA = Not applicable. SD = standard deviation. | | | | | | | | |

### **eTable 8. Associations of sleep duration trajectories between 1985-88 and 2007-09 with the risk of frailty, by defining the covariates based on** **the wave of the last available sleep duration measure (N=5,414).**

|  |  |  | **Model 1^a^** | | **Model 2^b^** | | **Model 3^c^** | |
| --- | --- | --- | --- | --- | --- | --- | --- | --- |
| **Sleep duration trajectories** | **Total**  **N=5,414** | **Frailty N=533** | **HR (95% CI)** | **p value** | **HR (95% CI)** | **p value** | **HR (95% CI)** | **p value** |
| Persistent long | 332 | 40 | 1.16 (0.83, 1.63) | 0.38 | 1.07 (0.76, 1.51) | 0.68 | 1.05 (0.74, 1.49) | 0.77 |
| From optimal to long | 414 | 43 | 0.95 (0.69, 1.32) | 0.77 | 0.96 (0.69, 1.33) | 0.81 | 0.93 (0.67, 1.30) | 0.68 |
| Persistent optimal | 2917 | 254 | 1.00 | NA | 1.00 | NA | 1.00 | NA |
| From short to optimal | 347 | 30 | 0.94 (0.64, 1.37) | 0.74 | 0.90 (0.61, 1.32) | 0.59 | 0.88 (0.60, 1.30) | 0.53 |
| Persistent short | 1404 | 166 | 1.28 (1.05, 1.57) | 0.01 | 1.21 (0.99, 1.48) | 0.06 | 1.16 (0.94, 1.42) | 0.17 |
| Data are presented as N or hazard ratio (95% CI). HRs are calculated by Cox proportional hazard model with age as the timescale, and the follow-up time (mean [SD]) is 10.0 [3.5] years. ^a^Adjusted for sex, ethnicity, educational level, occupational position, and marital status. ^b^Additionally adjusted for smoking status, alcohol consumption, and body mass index. ^c^Additionally adjusted for the use of central nervous system medications and multimorbidity. CI = confidence interval. HR = hazard ratio. NA = Not applicable. SD = standard deviation. | | | | | | | | |

### **eFigure 1. Flowchart of selecting the participants in the Whitehall II study.**

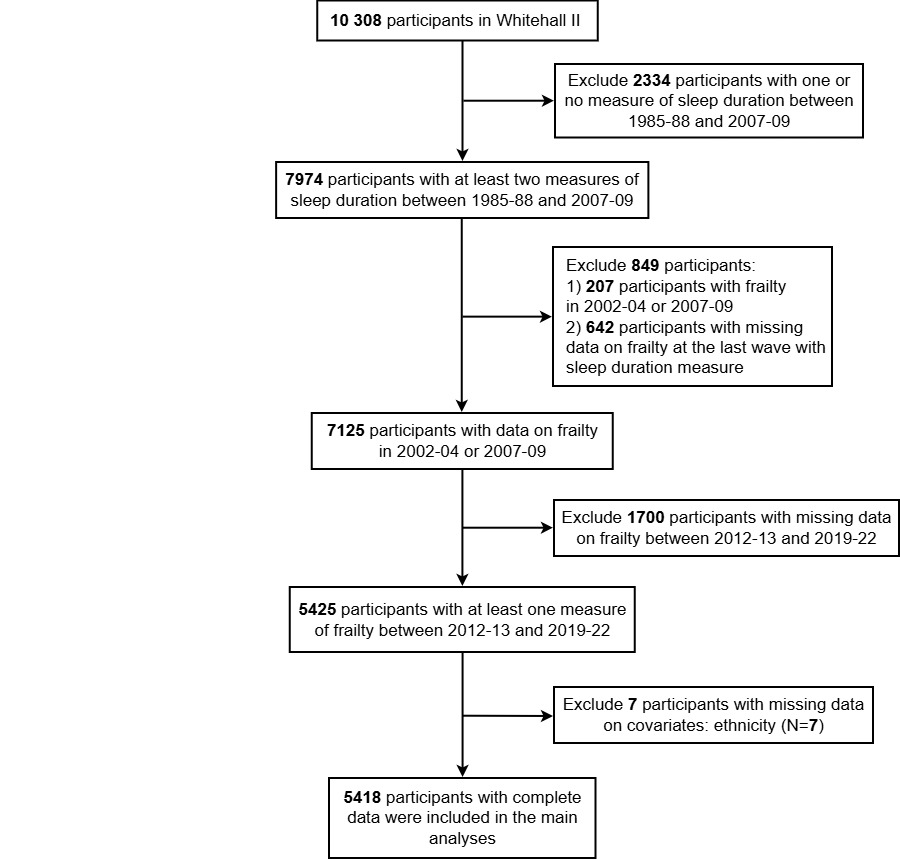
